# Four years of statewide wastewater metagenomics reveals the dynamics of human virome circulation and outbreaks

**DOI:** 10.64898/2026.12.02.26369386

**Authors:** Jackie Zorz, Justin. R. Clark, Marissa Cook, Marissa Minor, Katelyn Payne, Tulin Ayvaz, Juwan Cormier, Ezra Weng, Tasha M. Santiago Rodriguez, Matthew Ross, Sara Javornik Cregeen, Jennifer Deegan, Dustin Jaynes, Joseph Petrosino, Eric Boerwinkle, Michael J. Tisza, Anthony Maresso

**Affiliations:** The Alkek Center for Metagenomics and Microbiome Research, Department of Molecular Virology and Microbiology, Baylor College of Medicine, Houston, TX, 77030, USA; Department of Molecular Virology and Microbiology, Baylor College of Medicine, Houston, TX, 77030, USA; The University of Texas Health Science Center at Houston, Houston, TX, USA; Department of Public Safety, Dallas/Fort Worth International Airport, Texas, USA; Human Genetics Center, Department of Epidemiology, The University of Texas Health Science Center at Houston, Houston, TX, USA

## Abstract

Wastewater contains genetic material from thousands of viral species infecting humans, animals and plants, providing information essential to population and ecosystem health. Although wastewater surveillance has re-emerged as a necessary public health tool since the SARS-CoV-2 pandemic, emerging human pathogens and viruses infecting human-associated animals and plants remain overlooked. Here, we characterize the Texas wastewater virome using more than 4,800 weekly samples collected over four years from 42 sites across 15 municipalities. Using probe-based hybrid capture and metagenomic sequencing, we identified 1,311 viral species. Wastewater viromes exhibited consistent seasonal structure, a remarkably stable core and distinct geographic signatures reflecting regional industries and environmental conditions. Hundreds of non-human-associated viruses were also detected, with potential implications for economic damage and zoonotic spillover. These findings deliver on the promise of large-scale longitudinal wastewater metagenomics for virus pathogen monitoring and demonstrate the value of understanding viral ecology, strengthening integrated public health monitoring, and expanding wastewater surveillance to incorporate One Health goals.

## Introduction

Wastewater based epidemiology (WBE) has emerged as a powerful tool to track population-level disease spread, separate from health care seeking behavior, testing availability, or symptom presentation^1–3^. Municipal wastewater is effluent derived primarily from humans but may also contain rainwater, sewage, animal waste, and plant residues. Therefore, wastewater may be analyzed to provide a complete picture of biological and pharmaceutical compounds within a populated region^4,5^. First used to monitor the spread of poliovirus decades ago, interest in WBE was rapidly renewed during the SARS-CoV-2 pandemic, which highlighted the importance of surveillance and community preparedness in the event of emerging infectious diseases^6^. More recently, the resurgence of vaccine preventable diseases, like measles^7,8^, and the threat posed from zoonotic diseases, like avian flu^9^, has further increased the importance of early-warning systems capable of detecting emerging viral threats originating from multiple sources, before widespread clinical recognition^10^.

Current large-scale WBE approaches primarily rely on targeted molecular assays, such as quantitative or digital PCR, to measure the amount of pre-defined viral genomic material in wastewater^11–13^. Despite the sensitivity and quick turnaround time of targeted methods, they cannot provide an agnostic or unbiased view of untargeted pathogens in a sample. Additionally, PCR-based methods generally do not offer insights into the spread and evolution of specific sequence variants within the community. In recent years, sequencing-based approaches have emerged as alternative, complementary, and powerful detection platforms for not only targeted pathogens but also emerging viral species and the entire virome^14–16^. However, due to the comparatively low viral load in wastewater, detection of circulating viral pathogens through metagenomics can require billions of reads, leading to a potentially costly and computationally prohibitive protocol, especially when incorporating many sites and longitudinal sampling schemes^17,18^. Therefore, enrichment of both virus particles and viral genetic material from wastewater samples followed by massively parallel metagenomic sequencing is an effective method to increase the viral yield in wastewater metagenomes^19^.

In addition to viruses shed from infected humans, municipal wastewater can also contain viruses originating from non-human sources like diet, cohabitating pets, livestock, wildlife, and the environment^20^. As such, wastewater surveillance has the potential to provide a unified One Health perspective on viral circulation across human, agricultural, and ecological systems^20^, which includes the detection of viral candidates for zoonotic spillover. In practice, however, most targeted surveillance efforts focus on a small subset of human pathogens, leaving these broader virome dynamics underexplored.

In 2022, the Texas Epidemic Public Health Institute (TEPHI) funded Texas Wastewater Environmental and Biomonitoring (TexWEB), to our knowledge the first and longest continuous comprehensive viral wastewater metagenomics program in the world^1,19^. Expanding upon the initial study targeting ten sites in two cities^19^, TexWEB now incorporates 32 additional sampling sites and 13 additional municipalities over greater than 4 years (214 continuous weeks of samples), resulting in 4,880 samples and the most geographically extensive and temporally dense wastewater virome datasets to date^21^. The program has been very successful, leading to the high-level detection of significant viruses of concern such as measles^22^, avian flu^23^, parvovirus B19^24^, and HIV^25^, as well as building the first wastewater-based metagenomics dashboard (Seqboard)^26^, and is now actively tracking viruses that cause cancer^27^. To overcome the limitations in costly sequencing depth requirements for untargeted wastewater metagenomics, the program employs a probe-based viral hybrid capture enrichment strategy targeting thousands of human, animal, and plant viruses, followed by deep metagenomic sequencing. This approach allows for high-resolution detection and quantification of viral taxa through space and time, enabling integrated interpretation of viral dynamics across human, agricultural, and environmental systems. Here, we reveal the temporal, geographic, and ecological structure of the Texas wastewater virome and demonstrate its singular ability to detect expected and unexpected virus pathogen outbreaks with exquisite sensitivity.

## Results

### Metagenomic sequencing strongly correlates with clinical data for key pathogens

Data were collected from 42 wastewater sampling sites across 15 cities in Texas between May 2022 and June 2026 (Fig 1A), yielding a total of 4,880 samples (Fig 1C). Processing this sequencing data with *EsViritu*^28^ to obtain subspecies-level virome profiles, the efficacy of hybrid capture-based viral enrichment and WBE as proxies for clinical cases of key pathogens was investigated. To demonstrate the ability of this approach to track key pathogenic viruses, we considered seasonal respiratory viruses and some emerging pathogens of high significance. Publicly available clinical datasets of emergency room disease positivity rates from the pathogens SARS-CoV-2, RSV A/B, and Influenza A/B were obtained from the Texas State Health Department and compared with their wastewater abundance. Viral abundance was calculated using reads per kilobase of transcript per million filtered reads (RPKMF). Highly significant correlations were observed between Texas-wide clinical positivity rates and average weekly viral abundance across all sites for each of SARS-CoV-2 (Spearman’s ρ = 0.92), RSV A/B (Spearman’s ρ = 0.84), and Influenza A/B (Spearman’s ρ = 0.86) (Fig 1D-F). In the earlier investigation of a subset of this data^19^, high correlation between clinical cases and viral abundance in wastewater was also observed in two cities over a nine-month period. The expanded analysis presented here demonstrates that these strong correlations remain robust even when extended to 13 more cities over three additional years of data. This ultimately demonstrates that hybrid capture and metagenomics of wastewater is a reliable method for estimating regional viral load and translates efficiently to clinical observations in a population.

**Figure 1.**
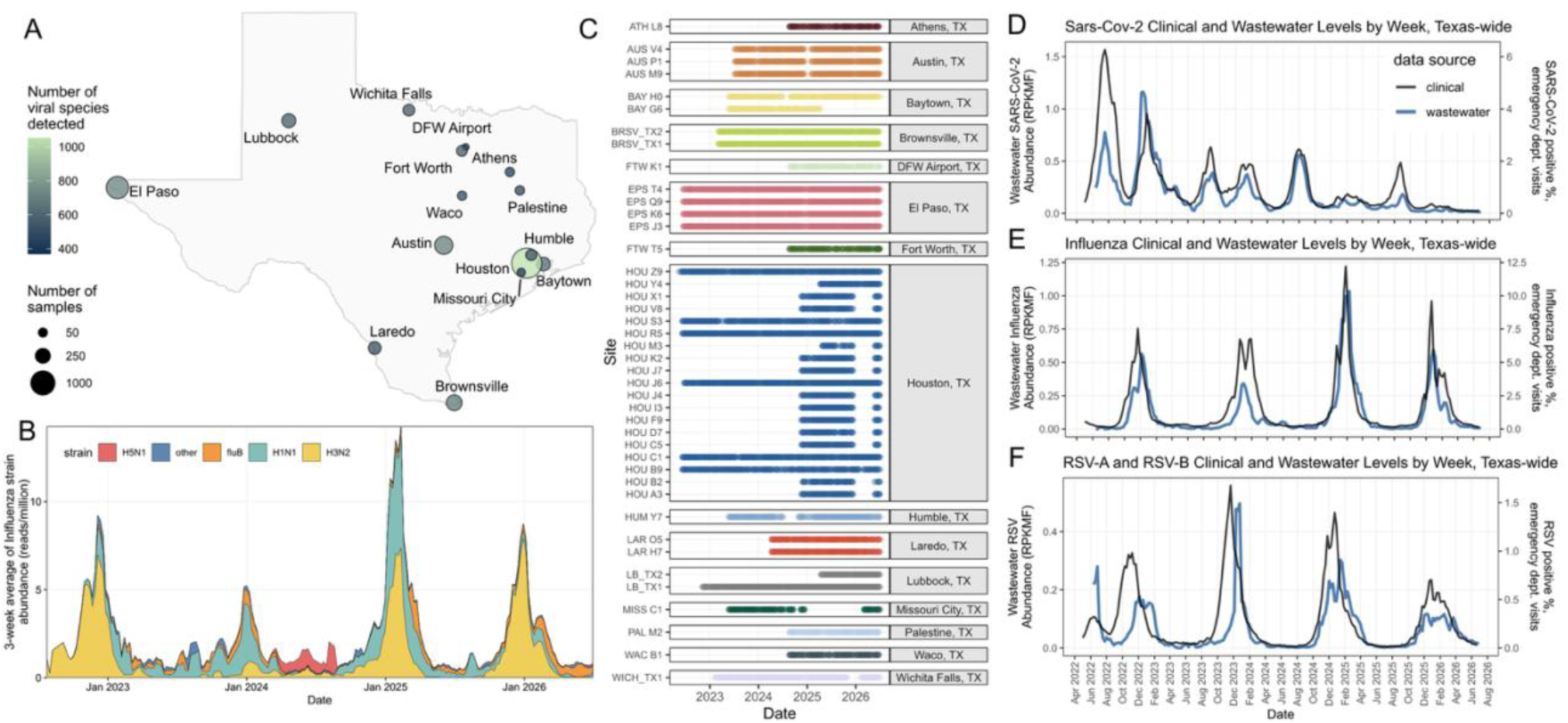
Texas-wide wastewater samples correlate with clinical disease levels. A) Map of Texas cities involved in the TexWEB wastewater sampling program. Color of point denotes number of viral species detected in that city over the entire study period, and point size denotes the number of samples for that city. B) Abundance of select Influenza serotypes (reads/million) over time across all Texas sites. C) Wastewater samples collected per site and city over time. Concurrent trends of wastewater viral abundance (blue) and clinical data (black) for D) SARS-CoV-2, E) Influenza A/B, and F) RSVA/B.

Metagenomics sequencing can result in sufficient coverage of genomic regions for pathogen genotyping, providing additional resolution in tracking viral circulation over space and time. For example, Influenza A serotypes could be resolved and tracked spatially and temporally. This revealed a progression from dominance of H3N2 serotype in the 2022/2023 flu season to dominance of the H1N1 serotype in the 2023/2024 flu season, to an even mixture of the serotypes in the 2024/2025 flu season, concluding with dominance of H3N2 in the latest 2025/2026 flu season (Fig. 1B). These patterns reflect the observations of Influenza A serotypes in clinical data^29^. Additionally, emerging and concerning zoonotic subtype H5N1 was detected beginning in 2024 wastewater samples (Fig. 1B), as we previously reported^23^. The paucity of reported human cases, but coincidence with reports of infected dairy cows^30^ sheds light on this platform’s ability to detect outbreaks in human-affiliated animals via diet or co-habitation. This ability is crucial for standing up an early warning system for the presence of potentially concerning emerging and zoonotic viruses.

### Wastewater viromes exhibit reproducible temporal cycles that are modulated by local geography and population characteristics

We next examined the structure and composition of the virome community over time. Virome composition exhibited a significant annual periodicity across the entire Texas wastewater network (Fig 2A), as an annual sinusoidal model provided a significantly better fit than a model without seasonal terms (ANOVA, *P* < 2.2 × 10⁻¹⁶, R² = 0.035). Samples separated by approximately 12 months exhibited lower Bray–Curtis dissimilarity than samples separated by approximately 6 months (mean dissimilarity 0.788 vs. 0.835; permutation test *P* = 0.001). Pairwise community dissimilarity increased with increased temporal separation between samples (Mantel *r* = 0.115, *P* = 0.001), suggesting that despite annual cyclical patterns, virome communities became more dissimilar over time. These cyclical patterns indicate that wastewater viromes undergo highly reproducible seasonal turnover, with community composition returning to a comparatively similar state each year despite substantial interannual variation in individual viral abundances.

**Figure 2.**
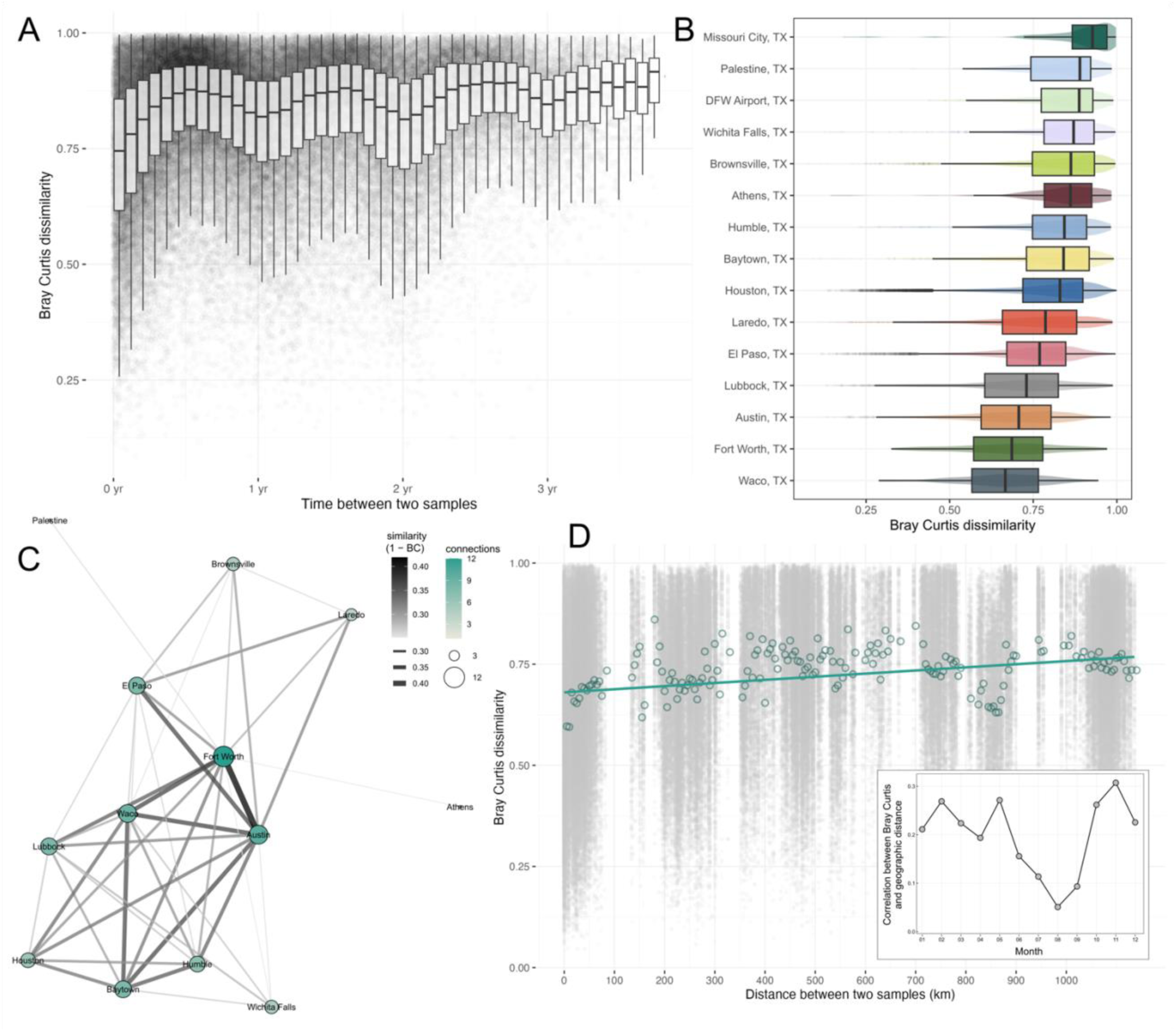
Virome community variation over time and space. **A)** Virome dissimilarity between pairs of samples collected across Texas as a function of the temporal interval separating them. Boxplots represent pairwise Bray–Curtis dissimilarities grouped by the number of months between sample collection dates. Comparisons include all possible sample pairs across cities (all-vs-all comparisons). B) City-level differences in annual virome composition. Boxplots show pairwise Bray–Curtis dissimilarities (BC) between samples collected from the same city during the same month but in different years. Waco exhibited the lowest dissimilarity (greatest similarity) from year-to-year, whereas Missouri City exhibited the highest interannual dissimilarity (lowest similarity). C) Network of average Bray–Curtis similarity (1 − BC) between cities, calculated using samples collected during the same month and year. Only edges representing similarity >0.25 were included. Edge width and color represent the average virome similarity between two municipalities, while node size and color represent the number of connections (degree) to other cities with similarity >0.25. The network was generated using the Kamada–Kawai layout algorithm. Missouri City and DFW Airport had no connections above the similarity threshold. D) Relationship between geographic distance and virome dissimilarity between sample pairs collected across Texas (distance–decay relationship). Open circles represent mean BC dissimilarity within 5-km distance bins. The green line represents the fitted linear regression (y = 7.78 × 10⁻⁵x + 0.68; adjusted R² = 0.03; P < 2.2 × 10⁻¹⁶). Pairwise comparisons only included samples collected during the same month and year. The inset shows the calculated Spearman correlation coefficient (ρ) between geographic distance and virome dissimilarity calculated separately for each month (complete results are presented in Supplementary Fig. 1).

To determine the consistency of seasonal virome dynamics within individual municipalities, we compared samples collected from the same municipalities during the same month across different years. On average, Waco, Fort Worth, Austin, Lubbock and El Paso exhibited the highest community similarity, and therefore seasonal regularity, from year to year (Fig. 2B). In contrast, Missouri City, Palestine, DFW Airport, Wichita Falls, and Brownsville displayed the greatest interannual variability, suggesting that local viral communities in these municipalities are more strongly influenced by stochastic or site-specific factors.

The state of Texas is larger than many nations (695,660 km^2^), encompassing many diverse biomes (e.g. coastal wetland, scrubland, and high desert), and population densities ranging from very rural (e.g., Anderson County: 21 people/km^2^) to metropolises (e.g., Dallas County: 1056 people/km^2^). We used this variation to assess the geographic correlates of virome composition. Virome composition showed significant geographic organization, with samples becoming more dissimilar with increasing physical distance (Mantel *r* = 0.056, *P* = 0.001). This distance-decay relationship became more pronounced when temporal variation was controlled for by comparing only samples collected during the same month (Fig. 2D, Mantel *r* = 0.19, *P* = 0.001). The strength of this relationship varied considerably throughout the year. November, May, and February exhibited the strongest distance-decay relationships, whereas August and September showed the weakest (Fig. 2D inset, Supplementary Figure 1). This seasonal variation suggests that geographic influences on virome composition are not constant throughout the year. Several factors may contribute to this pattern, including changes in environmental conditions and seasonality in viral circulation. Texas summers are characterized by widespread high temperatures and lower relative abundances of several dynamically circulating pathogens (Supplementary Table 1). In contrast, the period from late fall to spring brings greater seasonal and regional environmental variation, alongside increased circulation of respiratory and enteric pathogens, whose prevalence and timing of circulation may differ among regions (Supplementary Figure 2). These seasonal differences may contribute to the stronger geographic structuring of virome composition observed during certain months.

To identify municipalities with viromes that were most representative of and most distinct from the statewide viral community, we compared samples collected from different cities during the same month and year (Supplementary Figure 3). In addition to having the strongest internal seasonal trends, the cities of Austin, Waco, and Fort Worth consistently exhibited the greatest similarity to other municipalities within the same month and year, suggesting that their viromes closely reflect broader statewide viral circulation. These cities are situated along a major thoroughfare and centrally located within Texas which could facilitate the homogenization of the local virome with other municipalities in the state. In contrast, the DFW Airport catchment exhibited the most distinct virome composition, likely reflecting the highly transient population served by this facility. Network analysis further revealed regional structure, as cities with similar virome composition were geographically closer and shared fundamental environmental and sociological features (Fig. 2C). Strong connections between the central Texas cities of Austin and Fort Worth, and to a lesser extent, Waco, were evident. These cities also shared many connections with other municipalities, and acted as a bridge within the network, connecting the main eastern Texas metroplex (Houston, Humble, Baytown) with southwestern border cities (Laredo, El Paso, and Brownsville). The virome structure of rural towns Athens and Palestine were generally distinct from other municipalities but shared weak connections to Fort Worth which is the closest major center. Together, these findings demonstrate that Texas wastewater viromes are shaped by both predictable seasonal dynamics and inherent geographic structure, with local communities reflecting broader statewide patterns while retaining distinct regional signatures.

### The wastewater virome contains a consistently observed core and seasonal viral populations

In total, 1,311 viral species were identified across all samples (Fig 3C), with an average of 153 viral species observed per sample (Fig 3A). Wastewater virome diversity exhibited reproducible temporal and spatial patterns, with strong seasonal cycling and substantial variation among municipalities. Viral richness followed a reproducible annual cycle, peaking during winter (December–January; 162–165 species/sample) and reaching a minimum during summer (July–August; 142–144 species/sample) (Fig. 3E). This seasonal increase in diversity coincides with the winter peak of many enteric and respiratory viral infections.

**Figure 3.**
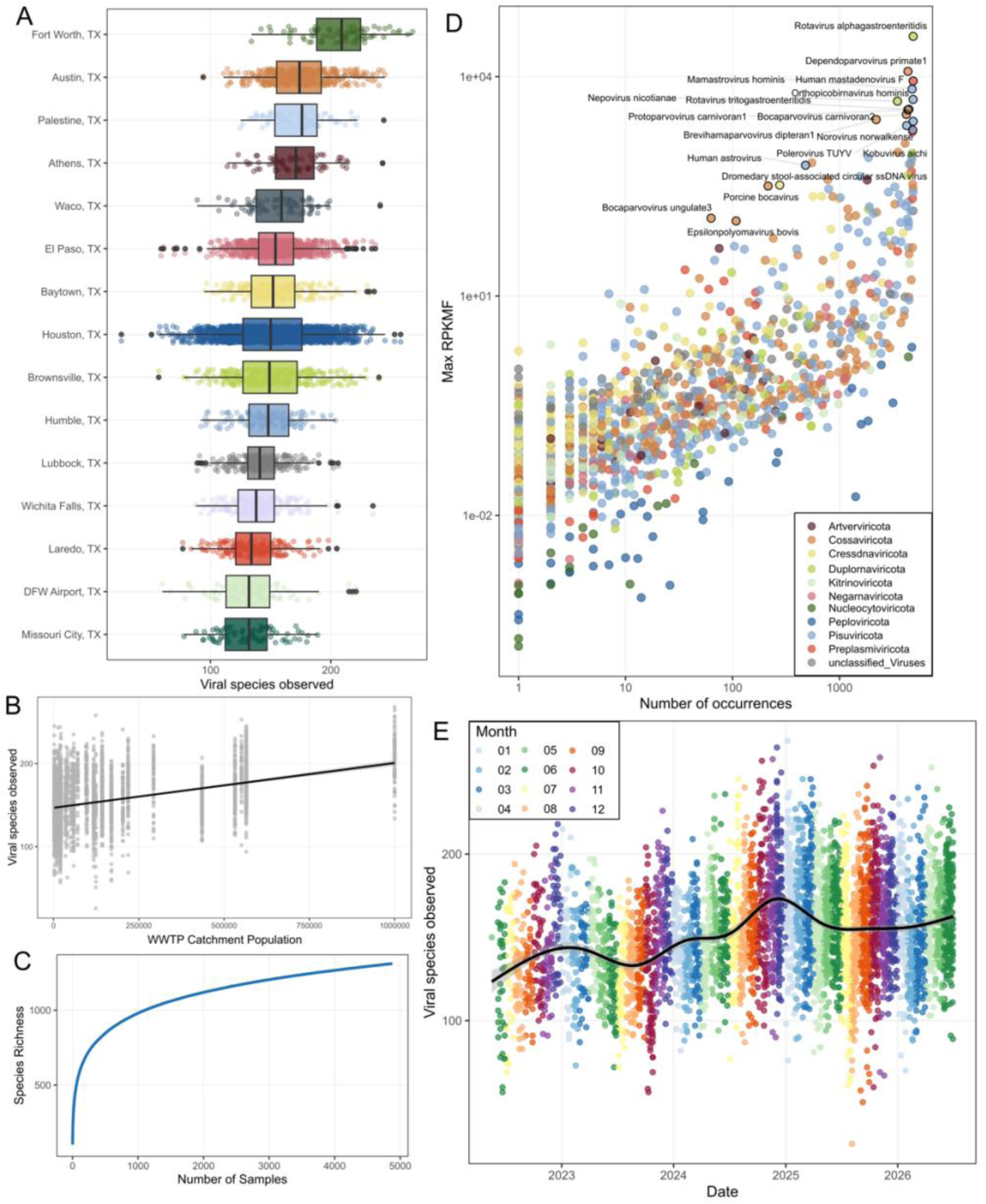
Texas-wide virome harbors extensive seasonal and geographic diversity alongside a consistent core of persistent viruses. A) Number of viral species observed per sample by city. B) Linear relationship between catchment population of wastewater treatment plant and the number of viral species observed (R^2^ = 0.14, p value < 2.2e^-16^). C) Species accumulation plot shows that the maximum viral diversity hasn’t yet been captured. D) Occurrence and maximum abundance for all species detected in the dataset. Points colored on viral phylum. Outlined points are labelled and represent abundant viruses. E) Viral diversity in all samples over time. Black line shows LOESS (locally estimated scatterplot smoothing) regression.

Of the 15 municipalities tested, Fort Worth exhibited the highest viral diversity (209 species/sample) and the Houston suburb of Missouri City and the DFW Airport site had the lowest (131 species/sample) (Fig. 3A). Viral diversity increased significantly, but weakly with the population served by each wastewater treatment plant (linear regression, R² = 0.14, *P* < 2.2 × 10⁻¹⁶; Fig. 3B), indicating that catchment population size does not explain all of the observed variation in virome richness. Notably, relatively small rural communities, including Athens and Palestine (12,857 and 18,544 wastewater treatment plant catchment populations, respectively), harbored unexpectedly diverse viromes (Fig. 3A), suggesting that local environmental characteristics also shape wastewater viral diversity.

We asked whether there is a “core” virome, similar to what is observed for other environmental microbiomes^31^. A relatively small portion of the virome was consistently observed (Fig 3D), while hundreds of additional viruses exhibited strong seasonal or geographically restricted occurrence. The pervasive core virome included the most abundant viruses, *Rotavirus alphagastroenteritidis* (Rotavirus A), *Mamastrovirus hominis* (Astrovirus), and *Human mastadenovirus F* (Fig. 3D). These viruses commonly cause gastrointestinal symptoms, increasing their viral load and detection in wastewater. *Norovirus norwalkense* (Norovirus), in addition to Rotavirus A, and *Human mastadenovirus F* were the most frequently observed viruses, with Rotavirus A detected in every sample (n = 4,880), Norovirus detected in all but one sample (n = 4,879), and Mastadenovirus F detected in all but three samples (n = 4,877). Other prevalent virome members included *Betapolyomavirus secuhominis* (JC polyomavirus, n = 4,871), *Orthopicobirnavirus hominis* (Human picobirnavirus, n = 4,870, recently identified as a bacteriophage^32^), and *Sapovirus sapporoense* (n = 4868), which were also observed in nearly all samples (>99.7%). Non-human associated viruses like the plant viruses *Nepovirus nicotianae* and *Tobamovirus fructirugosum,* and *Gyrovirus chickenanemia* targeting poultry, were detected in nearly every sample (>90%), and could therefore also be considered members of the core Texas wastewater virome.

### Signatures of the local environment are captured through wastewater metagenome sequencing

We next assessed if wastewater metagenomics can also report on the environmental virome. Beyond human-associated viruses, viruses associated with invertebrates, birds, animals, and plants were also detected in wastewater, many of which exhibited seasonal patterns consistent with their hosts or agricultural activities (Fig. 4A). In general, the abundance of bird-, human-, and animal-associated viruses peaked in the late fall and winter months. Human and bird viruses shared a very similar trend in dynamics throughout the year, while animal-associated viruses displayed a secondary, smaller, peak in early spring. In contrast, plant and invertebrate (mainly insect) associated viruses displayed peaks in May and June, and secondary peaks in early fall, largely coinciding with the warmer growing season and insect activity.

**Figure 4.**
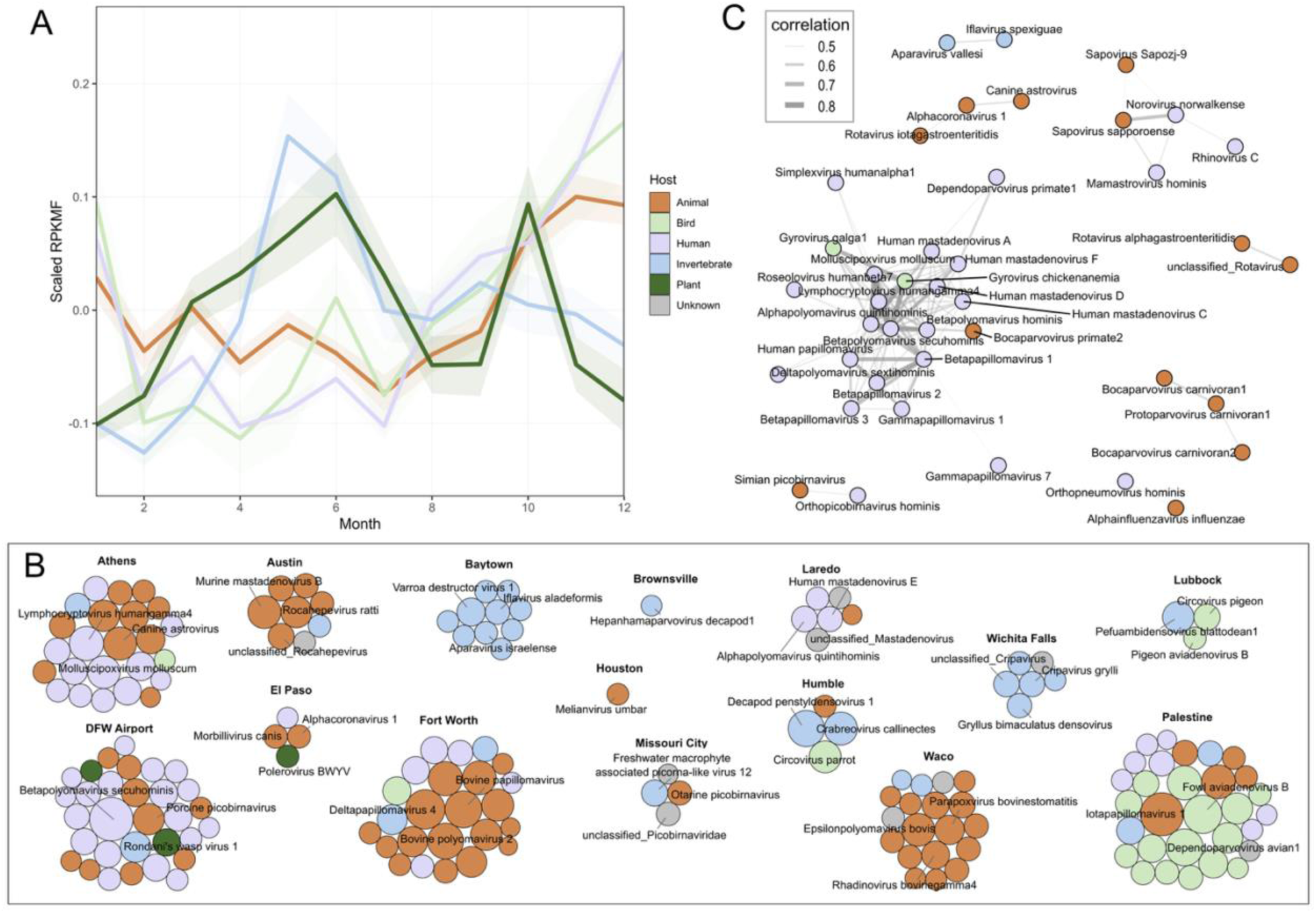
Host ecology organizes the wastewater virome at multiple ecological scales. A) Scaled abundance of individual viruses over time averaged by month and by host. Only viruses found in >25% of samples were included. B) Viral species significantly associated with each city (Indicator species analysis, *p* ≤ 0.001). Bubble size corresponds to the strength of association (Indicator species stat value). The top three strongest associations for each city are labelled. C) Network analysis based on Spearman correlation of viral abundance in the core virome in all samples. Only strong correlations >0.45 were included in the network, and only viruses found in at least 25% of samples were included in the analysis.

Viral species statistically associated with municipalities were identified using indicator species analysis (Fig. 4B, Supplementary Table 2). Each city harbored a unique set of associated viruses that in many cases reflected differences in the local environmental conditions and industrial activities of that city. Many of these viruses also have potential economic and public health implications. For instance, Palestine, Texas, a major poultry-producing region, was enriched with bird-associated viruses. Importantly, several of these viruses could cause significant damage to poultry flocks, including *Metapneumovirus avis*^33^, which was observed in a cluster of detections from August 2025 to March 2026 (Supplementary Table 1). Similarly, Waco and Fort Worth are regions known for their cattle industry, with many of their city-specific viruses infecting cows and other livestock. Viruses like *Pestivirus bovis*, associated with Waco but observed periodically across Texas, could be a significant risk to the health of cattle stocks and the economy of the region^34^. Baytown, a municipality of Greater Houston, is located on reclaimed low-lands and was strongly enriched in insect-associated viruses. Several of these viruses (e.g., Varroa destructor virus 1 and *Aparavirus israelense*) cause fatal infections in important pollinators like bees and could be a potential source of agricultural stress^35,36^.

Viruses targeting the same host categories were preferentially connected in the correlation network (Fig. 4C), suggesting they tend to co-vary. Host-type assortativity (preference for a node to attach to others with the same host type) was greater than expected under random assignment of host types to viruses (assortativity: 0.268 p; 2e^-4^). Additionally, a greater proportion of virus-virus correlations connected viruses sharing the same host type than expected from random host-label assignment (76.2% same host connections, *p*: 2e^-4^). This suggests that host lifestyle and ecology dictate patterns of viral spread within a region. One notable exception was a cluster linking the poultry-associated Gyroviruses with several papillomaviruses, polyomaviruses, and mastadenoviruses in both Houston and El Paso. Although these viruses infect different hosts, their repeated co-occurrence may reflect common inputs, likely general human waste inputs, or similar persistence patterns within wastewater. Furthermore, among the human viruses, clusters were additionally organized by mode of transmission, with viruses requiring bodily contact, like papillomaviruses and polyomaviruses forming connections, and gastrointestinal viruses transmitted through the fecal-oral route, including *Enterovirus*, *Sapovirus, Astrovirus*, *Norovirus*, and *Rotavirus* forming distinct connections. Transmission route is thus another factor, in addition to host, season, and geography, that can determine viral ecology.

### Wastewater metagenomics captures seasonal trends of underreported pathogens and outbreaks of rare viruses of concern

A major advantage of untargeted, or agnostic, metagenomic sequencing of wastewater is its ability to detect pathogens that are not routinely included in targeted surveillance approaches but may nevertheless be important to public health^37^. These include viruses that are usually absent, but when present may signal emerging outbreaks or zoonotic spillover, as well as viruses that circulate routinely and cause substantial morbidity but are not typically the focus of wastewater surveillance. These detections are an often underrepresented but medically important fraction of WBE that could be used as a tool to help inform decision making by public health officials and diagnoses by clinicians.

We first examined viruses with the potential for emergence or outbreak activity by compiling detections of viruses associated with arboviral disease, vaccine-preventable disease, and zoonotic spillover (Fig. 5A). Five arboviruses of human health concern (chikungunya, Oropouche, dengue, Venezuelan equine encephalitis, and West Nile viruses), were detected during the study period. West Nile virus, which is endemic in Texas and typically exhibits increased transmission during the warmer months, was detected in Houston, El Paso, Baytown, and Austin. The occurrence of arboviruses in wastewater illustrates the potential for metagenomics to supplement current surveillance methods, including mosquito traps^38^, to better track these harmful diseases. Surveillance of these vector-borne diseases is particularly important in the context of a warming climate, which will continue to increase the habitat range of disease-carrying mosquitoes^39^.

**Figure 5.**
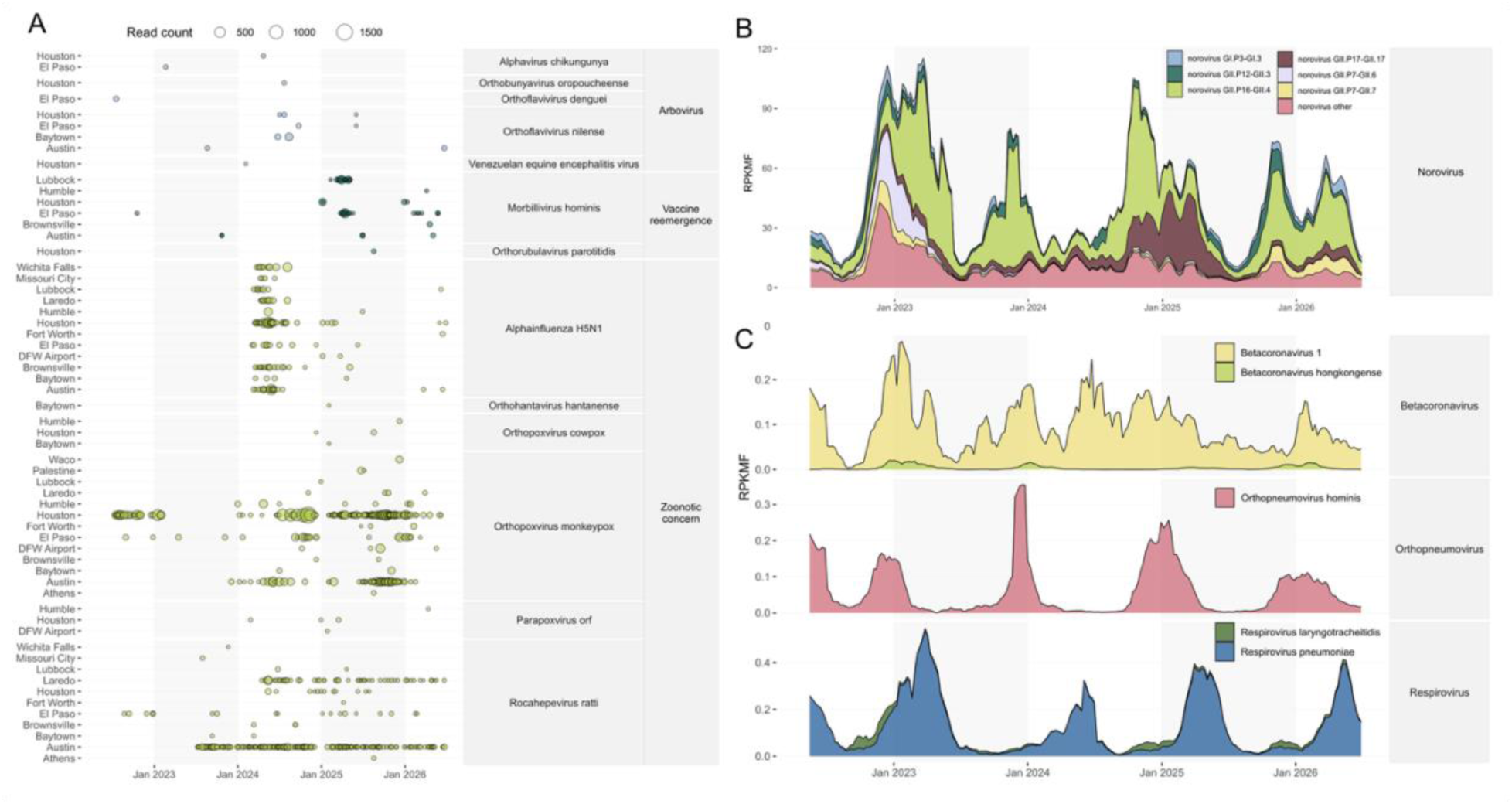
Temporal dynamics of outbreak-associated and underreported viruses in Texas wastewater. A) Detections of viruses with outbreak potential, including arboviruses, vaccine reemergent viruses and zoonotic viruses. Seasonal Texas-wide trends of underreported pathogens captured in wastewater metagenomes, including B) noroviruses, and C) respiratory viruses.

Measles virus was detected on several occasions throughout the study period. The first incidence coincided with a clinical case in Houston in January 2025^22^. Following this, there were several detections in Lubbock and El Paso occurring concurrently with the west Texas Measles outbreak from February to April of 2025 (Fig. 5A). In 2026, measles virus was again detected in Lubbock, El Paso, and Houston, which could be attributed to both the more widely circulating D8 genotype, and the B3 genotype (Supplementary Table 1) more commonly found outside of North America. Additionally, there was a detection of Mumps virus (*Orthorubulavirus parotitidis*) in Houston in 2025, although there was no corresponding clinical case. With the rise in vaccine hesitancy and decrease in vaccine coverage, WBE becomes an increasingly important unbiased source for detecting vaccine-preventable viral spread in communities, particularly when infections are mild, unrecognized, or incompletely reported.

There were several viruses detected of zoonotic origin with the potential or proven ability to spill over into human infections. Mpox (*Orthopoxvirus monkeypox*) was detected frequently across Texas but was most prevalent in the major city centers of Houston, Austin, and El Paso. Alphainfluenza strain H5N1 was detected across many municipalities in Texas in 2024, as previously reported^23^, with continuing detections at lower frequency in subsequent years. *Rocahepevirus ratti*, which primarily infects rodents, is an emerging zoonotic cause of hepatitis E^40,41^. Association of this virus with Austin (Fig. 4B), and the presence of the virus in other cities including El Paso, Laredo, and Houston (Fig. 5A), demonstrates the potential for wastewater surveillance to identify emerging zoonotic viruses circulating within urban environments, and could help to inform population health programs and medical diagnostics in those areas.

We tracked the dynamics of several widely circulating pathogenic viruses throughout the study period. Noroviruses (Fig. 5B) were ubiquitous, with spikes in the winter and spring months. The strain GII.P16-GII.4 was abundant throughout, however there were shifts to other dominant strains like GII.P17-GII.17 in early 2025, and GII.P7-GII.6 in early 2023. There were also periodic detections of the water-borne GI subtype. Respiratory illness-causing Beta-coronaviruses were nearly always detected but generally peaked in winter. Parainfluenza viruses (respiroviruses), which can cause severe illness in young children, also exhibited seasonal peaks that typically occurred in the springtime after the winter peaks in RSV (Orthopneumovirus) (Fig. 5C). The enteroviruses, including enterovirus A, one of the causes of Hand Foot and Mouth disease, exhibited a biannual pattern of abundance with stronger peaks every other year in late fall (Supplementary Figure 4), while other key pathogens, like the chickenpox and shingles causing Varicellovirus, and Hepatitis A and B were detected throughout (Supplementary Figure 4).

Collectively, these observations demonstrate that untargeted wastewater metagenomics can simultaneously capture rare viruses of emerging public-health concern and the temporal dynamics of routinely circulating pathogens. This combination provides a broader view of community viral circulation than surveillance approaches restricted to predefined targets and creates opportunities to identify unexpected or underreported viral activity before it becomes apparent through conventional clinical surveillance.

## Discussion

Four years of continuous wastewater sampling across over a dozen cities in the state of Texas reveals that (1) the wastewater virome is highly seasonal, and can accurately reflect major emerging pathogens of concern and seasonal illnesses; (2) the virome is highly diverse with over 1,300 different species detected and not yet saturated; (3) the virome shows strong geographic individuality with physically and economically closer regions showing more similarity in composition and airports and small towns representing outliers in terms of their virome composition; (4) that the size of the catchment population is not the sole driver of viral heterogeneity; and (5) that wastewater metagenomics is organized across ecological scales and can report on animal, insect, and plant viruses important for other human industries and possible zoonotic events. Wastewater metagenomic sequencing thus continues to provide a comprehensive view of viral communities circulating within human populations and the surrounding environment.

Probe-based hybrid capture of wastewater-derived genomic fragments combined with metagenomic sequencing is the right fit for a changing world. In the first years of the SARS-CoV-2 pandemic, a singular focus on monitoring this pathogen was well-justified considering mortality burden and paucity of preventative or therapeutic medicines. However, the ensuing years have shown that public health threats are complicated and difficult to predict^42,43^. For example, decreasing rates of vaccine uptake likely facilitate prolonged outbreaks and individual detections of previously eradicated viruses like measles and mumps viruses (Fig. 5A). Meanwhile, a combination of viral evolution, climate change, and interspecies contact increases the odds of zoonotic virus spillovers from pathogens such as H5N1 Influenza, West Nile virus, and Chikungunya virus^44,45^ (Fig. 5A). Therefore, the scalability, sensitivity, broad purview, and modularity (additional capture probes for new targets can be added trivially) of this methodology demonstrate robustness and clarity for monitoring the pathogens harming our population and society.

We note several caveats. First, while the hybrid capture approach employed here can enrich for virus genome fragments with less than 90% nucleotide identity to the probe sequences^46^, truly novel pathogens may escape detection. Second, sample-to-response times are not assessed here, but future developments should focus on decreasing this interval as some pathogens like influenza have a doubling time on the order of 2 to 4 days^47^. Third, while individual viruses like pepper mild mottle virus and chicken gyrovirus are in human diets and wastewater detections likely derive from human excrement, the source of many non-human viruses in these data is ambiguous^48^. Local industries (e.g. poultry viruses in Palestine, TX) seem to contribute (Fig. 4B), but additional data beyond municipal wastewater may be necessary to disentangle multiple possible sources including diet, industry, pets, and wild animal inputs. Fourth, monitoring of other pathogens like bacteria and fungi are not compatible with the protocols used here, and the generalization of these methodologies and threat models has not yet been demonstrated for cellular organisms.

While the WBE field is far from “solved”, the data highlighted here show that a real wastewater virome program detects and quantifies a myriad of public health threats, including expected and unexpected pathogens. We urge public health officials and governments to embrace and improve upon this approach to enhance the dissemination of medical resources and prevent the next pandemic.

## Methods

### Sample collection

Sample collection, library preparation, and sequencing followed the methods described by Tisza et al. (2023)^19^. Briefly, 100–500 mL of raw wastewater was collected in 500 mL leak-proof, pre-labeled bottles from 42 wastewater treatment plant sites across 15 Texas municipalities. Treatment plant identities were coded at the request of public health officials. Following collection, the exterior surfaces of the sample bottles were decontaminated with 10% bleach before transfer to a clean area. Samples were sealed in biohazard bags and shipped overnight to the Alkek Center for Metagenomics and Microbiome Research at Baylor College of Medicine (Houston, TX) in insulated shipping containers with absorbent material and ice packs.

### Library preparation and viral hybrid capture

Upon arrival, samples were barcoded and stored at 4 °C until processing. A 50 mL aliquot of each wastewater sample was centrifuged at 3,374 × g for 10 min to separate solid and liquid fractions. The supernatant was vacuum filtered through ion-based cellulose filter paper, and the virus-containing filter was transferred to a bead-beating tube containing lysis buffer. Samples were homogenized for 1 min at 5 m/s, rested for 1 min, and homogenized for an additional 1 min. The lysates were then centrifuged at 14,000–17,000 rpm for 2 min, and DNA and RNA were extracted using the QIAamp Viral RNA Mini Kit (Qiagen).

RNA extracts were converted to cDNA using the ProtoScript II First Strand cDNA Synthesis Kit, NEBNext Ultra II Non-Directional RNA Second Strand Module, and Random Primer 6 (New England Biolabs). For library construction, 25 ng of the combined cDNA and DNA was processed using the Twist Library Preparation EF 2.0 Kit and Twist Universal Adaptor System (Twist Biosciences). Libraries were pooled at equal mass, with a maximum of 16 samples per pool and a total input of 1,500 ng per pool. Viral sequences were enriched using the Twist Comprehensive Viral Research Panel (Twist Biosciences) by hybridization at 70 °C for 16 h. Following hybrid capture, pooled libraries were PCR-amplified for 12 cycles and sequenced on an Illumina NovaSeq 6000 using an SP flow cell to generate 2 × 150 bp paired-end reads. Raw sequencing data were converted from binary base call (BCL) files to FASTQ format and demultiplexed according to dual-index barcodes using Illumina *bcl2fastq* software.

### Sequence processing and virus identification

Raw sequencing reads were first filtered for quality using *fastp*^49^, and then analyzed using *EsViritu* (v1.1.6)^28^ and the corresponding *EsViritu* database (v3.2.4) using default parameters. Reads belonging to known vectors were removed prior to running *Esviritu* using *vector_read_removal* (<u>github.com/mtisza1/vector_read_removal</u>, v0.1.1.), which uses *minimap2*^50^ to map reads to a database of known vectors. For each detected virus, abundance was calculated as reads per kilobase of reference genome per million filtered reads (RPKMF). A virus was considered positively detected when at least one unambiguous read uniquely assigned to the species of interest was identified

Using the quality filtered reads, Influenza serotypes were classified using *influenza_a_serotype* (v0.2.1, github.com/mtisza1/influenza_a_serotype) and the corresponding database (liteDB_v1.1).

### Ecological and statistical analyses

All statistical analyses were performed in R (v4.5.0). Data processing and visualization were conducted using the *tidyverse* (v2.0.0), with ecological analyses performed using *vegan* (v2.7-3)^51^, and *indicspecies* (v1.8.0)^52^ packages. The SV40 (*Betapolyomavirus macacae*) process control was removed prior to all downstream analyses.

Clinical data was obtained from the Texas Respiratory Illness Interactive Dashboard (https://texas-respiratory-illness-dashboard-txdshsea.hub.arcgis.com/pages/texas-statewide-emergency-department-visits-for-respiratory-illnesses), specifically using the “Weekly Emergency Department Visits by Viral Respiratory Illness Type, as a Percent of All Emergency Department Visits” data (“Weekly_ED_Visits_by_Viral_Respiratory_Illness_Type.xlsx”).

#### Diversity and community analyses

Community composition was evaluated using Bray-Curtis dissimilarity calculated from virus abundance tables using the *vegdist* command from *vegan*. To calculate the physical distance between two samples, the command *distm* from the *geosphere* package (v.1.5-20)^53^ was used, with *fun = distHaversine.* Mantel tests were performed using the command *mantel* from the *ecodist* (v2.1.3) package^54^ with *mrank = TRUE*, and *nperm = 9999*. Rarefaction curves were generated using the *rarecurve* command from *vegan* with 200 steps. In analysis of alpha diversity, the number of viral species observed, i.e., the number of unique species level taxonomy in the *EsViritu* output, was used as a metric for species richness.

To visualize similarities in viral community composition among cities, mean pairwise Bray–Curtis dissimilarities were calculated using sample pairs collected during the same month and year. Dissimilarities were converted to similarity scores (1 − Bray–Curtis), and city pairs with similarity scores ≥0.25 were retained to construct an undirected network. Network nodes represented cities, with node degree indicating the number of connections to other cities, and edge weights representing viral community similarity. Network visualization was performed using a Kamada–Kawai layout in the R package *ggraph* (v2.2.2)^55^.

To evaluate temporal patterns in viral community composition, pairwise Bray–Curtis dissimilarities were classified according to temporal separation. Comparisons representing approximately 6 months (152–243 days) and 12 months (335–395 days) were extracted, and mean, median, and standard deviation of Bray–Curtis dissimilarities were calculated for each interval. Differences in mean dissimilarity between intervals were assessed using a permutation test (999 permutations), in which temporal-period labels were randomly shuffled among comparisons. Two-sided P values were calculated as the proportion of permutations with absolute differences equal to or greater than the observed difference.

Annual periodicity in Bray–Curtis dissimilarity was further evaluated using a sinusoidal linear regression model incorporating sine and cosine terms of temporal separation, with a period of 365.25 days (below). Model fit was compared with an intercept-only null model using an analysis of variance (ANOVA). The amplitude of the annual cycle was calculated as the square root of the sum of the squared sine and cosine coefficients.

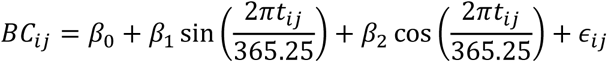

Where *BC_{ij}_*represents the Bray–Curtis dissimilarity between samples *i* and *j*; *t_{ij}_* represents the number of days separating the sampling dates; 365.25 represents the annual cycle in days; and β₁ and β₂ are the sine and cosine coefficients describing the annual periodic pattern.

#### Indicator species analysis

Viral species associated with individual municipalities were identified using the *multipatt* function in the *indicspecies* package, using the parameters *func = “r.g”, duleg = TRUE,* and *control = how(nperm=999)*. Indicator species were included in Fig. 4B only if they were highly significant with a *p* ≤ 0.001 (Supplementary Table 2).

#### Temporal and host-group analyses

Viral species that were observed in >25% of samples were assigned to host categories based on published host information (n = 132, Supplementary Table 3). For comparisons of seasonal dynamics among host groups, each viral species was individually standardized across time by scaling time series abundances prior to averaging these scaled abundances within host groups and month. This normalization allowed seasonal trends to be compared independently of differences in absolute virus abundance.

#### Correlation network analysis

Correlation networks were constructed using viruses detected in at least 25% of samples. Pairwise Spearman rank correlations were calculated from abundance (RPKMF) data, and strong correlations (ρ > 0.45) were retained for network construction. Networks were visualized using igraph (v2.2.2)^56^ and ggraph (v2.2.2)^57^, with nodes colored according to the primary host group of each virus. The Fruchterman Reingold “fr” graph layout was used for visualization.

## Data Availability

All data produced have been deposited to ncbi: BioProject PRJNA966185

https://www.ncbi.nlm.nih.gov/bioproject/?term=PRJNA966185

