## Supplementary Information for "Four years of statewide wastewater metagenomics reveals the dynamics of human virome circulation and outbreaks"

[a]co-corresponding authors: eric.boerwinkle@uth.tmc.edu,

michael.tisza@gmail.com, maresso@bcm.edu

**Affiliations**

### Supplementary Tables

- **Supplementary Table 1.** EsViritu output for all samples
- **Supplementary Table 2.** Indicator species table. Results from indicator species analysis including host designation for all viruses that were highly significantly associated with a city ($p \leq 0.001$).
- **Supplementary Table 3.** Viruses found in >25% of samples and their broad host category.

### Supplementary Figures

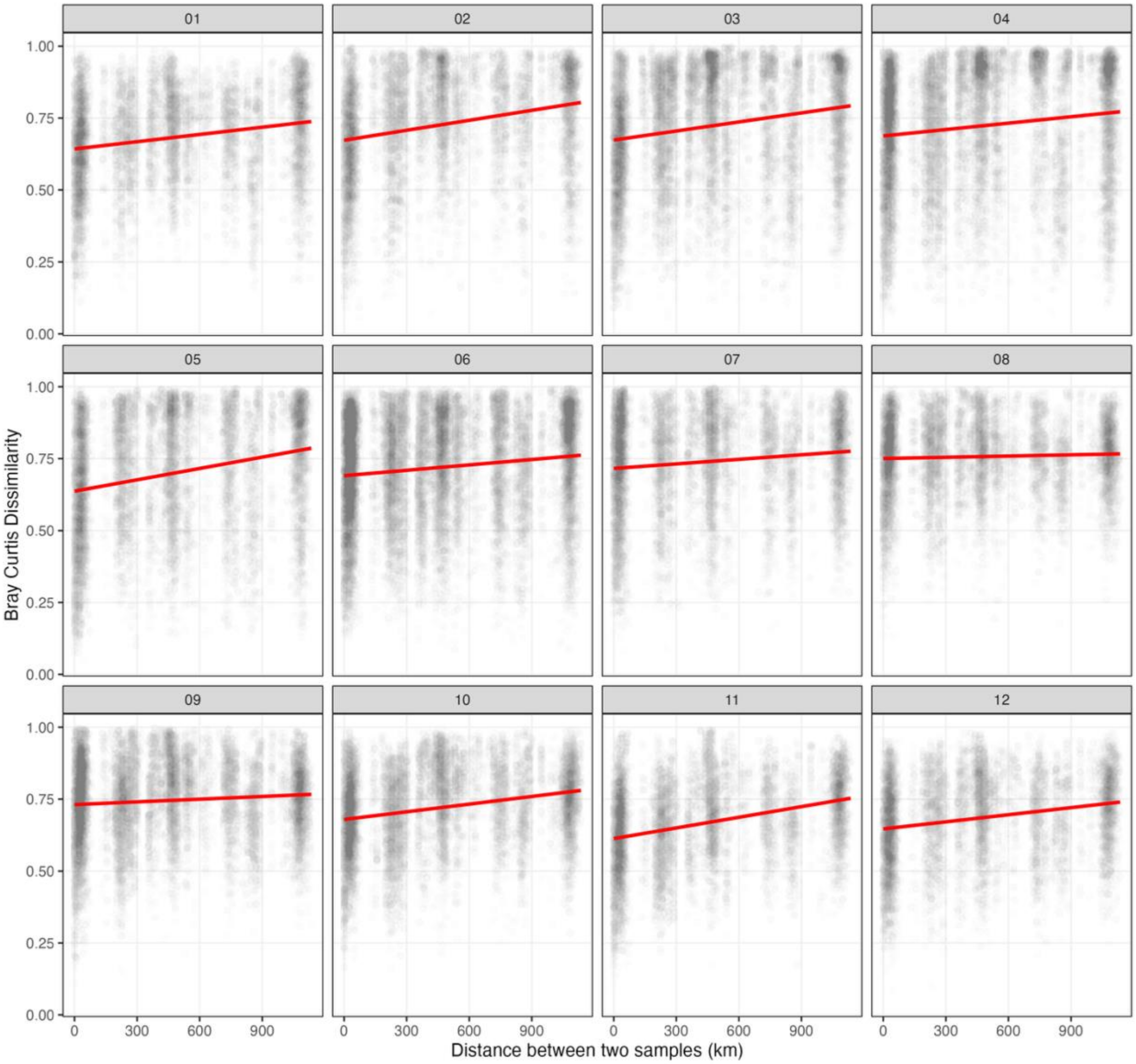


**Supplementary Figure 1.** Relationship between Bray Curtis dissimilarity and the physical distance separating two samples taken within the same month and year. Each panel corresponds to a different month. Red lines show fitted linear regressions.

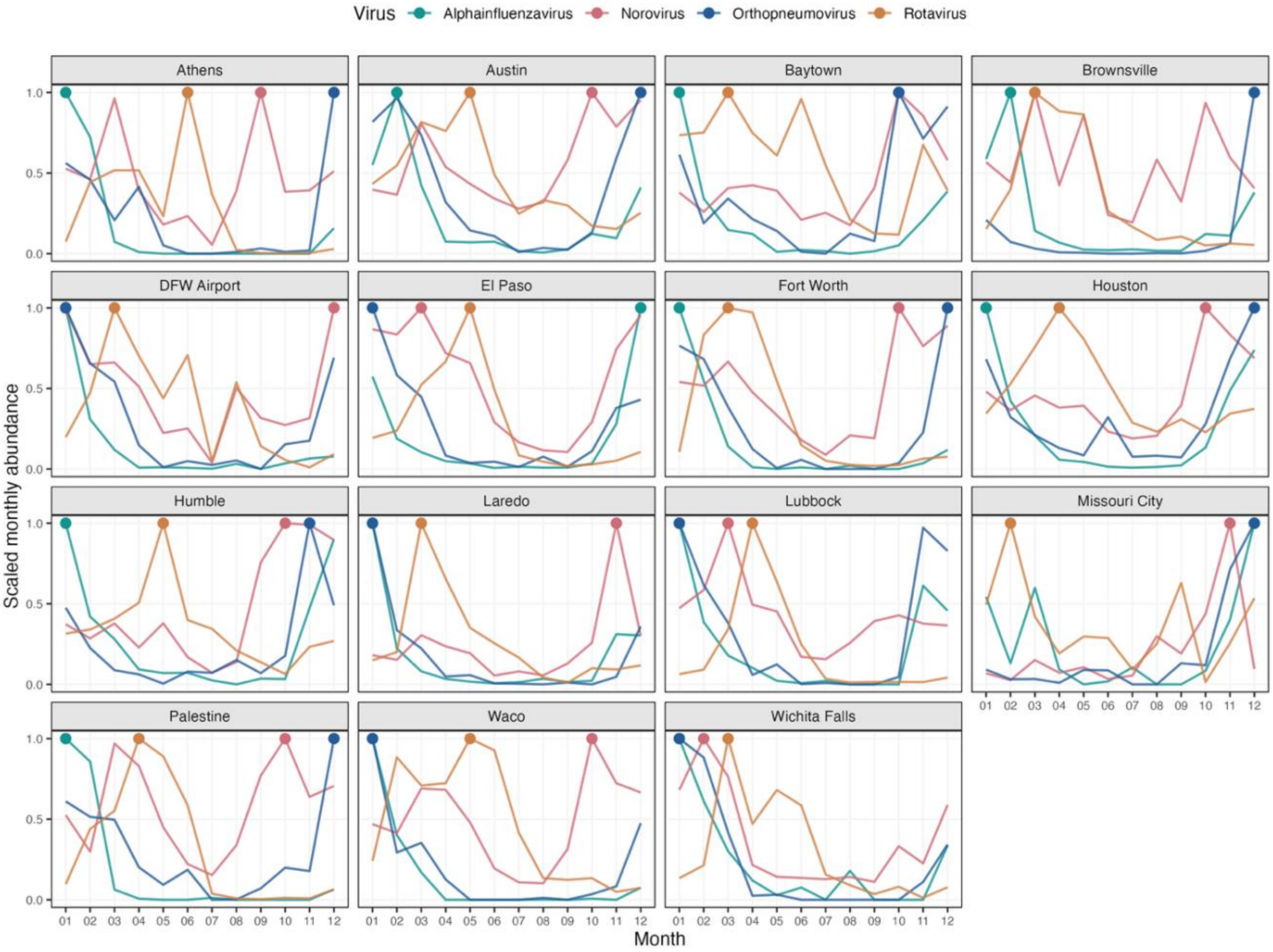


**Supplementary Figure 2.** Scaled average abundance of key pathogenic viral genera over an annual cycle in each municipality. The month that experiences the peak viral load for a particular viral genus is shown with a point.

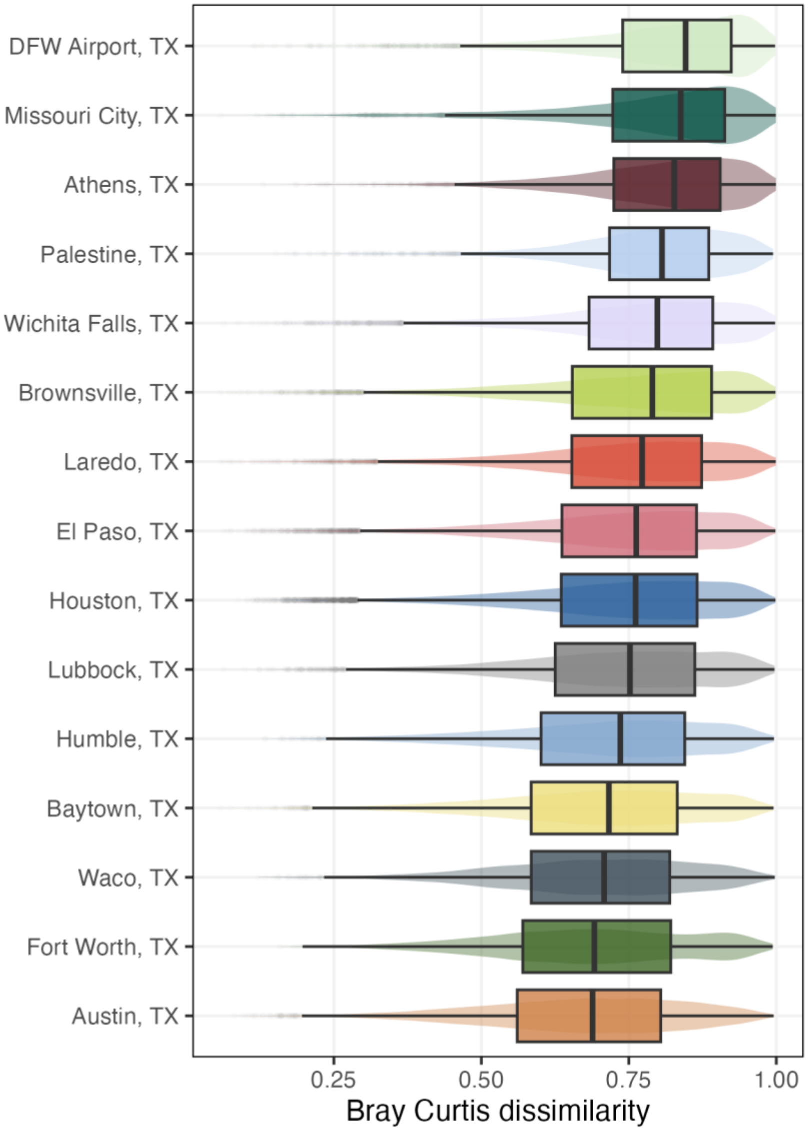


**Supplementary Figure 3.** City-level similarity in virome composition. Boxplots show pairwise comparisons of Bray Curtis dissimilarity between samples from each city and samples collected at other cities within the same month and year. Austin is the city that is most similar to other cities at around the same time, whereas the DFW Airport site is the least similar to other cities.

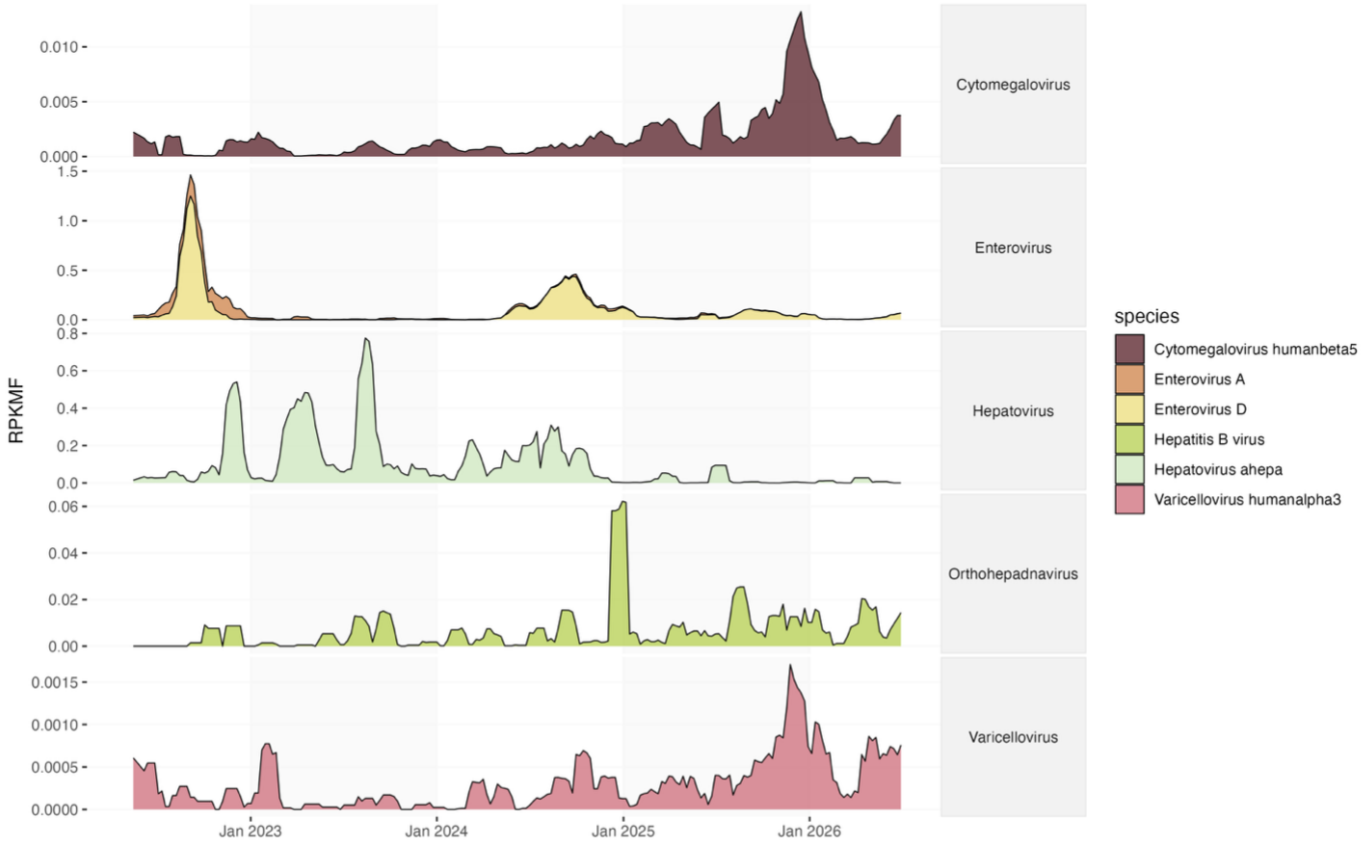


**Supplementary Figure 4.** Seasonal Texas-wide trends of underreported systemic pathogens captured in wastewater metagenomes.
